# Long-term outcomes in anti-HMGCR immune-mediated necrotizing myopathy

**DOI:** 10.64898/2026.12.29.26371690

**Authors:** Marwin Groener, Eugene Krustev, Michael R. Bene, Peixi Ge, Julie J. Paik, Christopher Mecoli, Jemima Albayda, Brittany Adler, Timothy Kaniecki, Andrew L. Mammen, Lisa Christopher-Stine, Eleni Tiniakou

## Abstract

**Objectives:** To describe long-term outcomes in anti-HMGCR immune-mediated necrotizing myopathy (IMNM) and determine whether age at onset and statin exposure independently predict recovery.

**Methods:** We conducted a retrospective study of patients with anti-HMGCR IMNM evaluated at the Johns Hopkins Myositis Center between 2003 and 2024. Strength was assessed using bilateral arm abductor and hip flexor manual muscle testing (MMT2; range 0–40). Recovery was defined as reaching full strength (MMT2 = 40) and relapse as subsequent decline to MMT2 ≤36. Time to recovery was analyzed with Kaplan-Meier and Cox proportional hazards models. MMT2 trajectories were evaluated with mixed-effects models.

**Results:** Of 218 patients, 77.1% were statin-exposed. Statin-naïve patients were younger at onset (38.2 vs. 59.8 years, p<0.001). Over a median follow-up of 3.1 years, 54.7% recovered, and 54.5% reached a creatine kinase (CK) of ≤200 U/L. Yet, 39.8% of patients with full strength relapsed and only 7.6% were off immunosuppression at last follow-up. CK >1000 U/L at full strength was associated with increased incidence of relapse. Recovery was less common in statin-naïve patients (30.3% vs. 58.5%, p=0.006) and in those with onset before age 50 (p<0.001). In multivariable models, older onset age predicted recovery (HR 1.42/decade, p=0.005), whereas statin exposure did not (HR 1.12, p=0.80). Mixed-effects models supported faster MMT2 improvement with older onset age independent of statin exposure.

**Conclusions:** In the largest anti-HMGCR IMNM cohort to date, only half regained full strength, and relapse after recovery was common, particularly with CK >1000 U/L. Younger age at onset, independent of statin exposure, predicts poor recovery.

**KEY MESSAGES:** *What is already known on this topic:*

- Anti-HMGCR immune-mediated necrotizing myopathy (IMNM) is a rare autoimmune muscle disease leading to severe proximal muscle weakness that affects both statin-exposed and –naive patients.
- Younger, statin-naïve patients appear to experience worse outcomes. Given the increasing prevalence of statin exposure with age, disentangling the independent effects of age and statin exposure on outcomes remains challenging.

*What this study adds:*

- In the largest cohort of anti-HMGCR IMNM patients to date, roughly half of patients recovered full strength, nearly all within the first 2 years of follow-up.
- Younger age of disease onset, particularly before age 50, was independently associated with a lower likelihood of full muscle recovery, whereas prior statin exposure was not associated with prognosis.
- Despite achieving full strength recovery, approximately 35% of patients experienced disease relapse within three years. Creatine kinase (CK) levels >1000 U/L were associated with an increased risk of relapse.

*How this study might affect research, practice or policy:*

- The substantial proportion of patients who fail to achieve full strength recovery, together with the high frequency of relapse, highlights the need for more effective treatment strategies in anti-HMGCR IMNM.
- Full strength recovery occurs more often within the first two years suggesting a potential window of opportunity for therapeutic intervention and supporting the investigation of early treatment intensification, particularly in younger patients who are less likely to fully recover.
- The identification of younger age, rather than statin exposure, as an independent predictor of poor recovery highlights the need to investigate age-related differences in disease pathogenesis and treatment response.
- In patients who have recovered full muscle strength, persistent CK elevations (>1,000 U/L) may indicate increased relapse risk necessitating treatment escalation.

## INTRODUCTION

Anti-3-hydroxy-3-methylglutaryl-CoA reductase (HMGCR) immune-mediated necrotizing myopathy (IMNM) is a rare autoimmune muscle disease characterized by muscle necrosis and weakness (1). The disease is defined by the presence of autoantibodies against HMGCR, a critical enzyme in the cholesterol biosynthesis pathway (2). An increasing body of literature suggests that HMGCR autoantibodies are pathogenic, although the exact mechanism remains elusive. Accumulation of lipid droplets, stemming from inhibition of enzymatic HMGCR activity, and complement-mediated myonecrosis have been implicated (1).

Anti-HMGCR IMNM has been linked to prior statin use, which is the most commonly prescribed class of cholesterol-lowering medications and inhibits HMGCR. Indeed, most patients in the US and Europe with HMGCR IMNM are older and previously exposed to statins. The prevalence of statin exposure ranges from 38 to 100% in US cohorts, and from 15 to 100% in European cohorts (3). However, not all patients with anti-HMGCR IMNM have been exposed to statins. There is a subgroup of statin-naïve patients without a clear triggering exposure. Interestingly, in Asia, the percentage of patients without prior statin use is much higher, with rates between 41-87% (1). It is thought that in these patients exposure to other natural sources of HMGCR inhibitors, such as compounds found in red yeast rice, puh-er tea or certain mushrooms, could have contributed to the development of the autoimmune response (3,4). Additionally, juvenile anti-HMGCR IMNM, defined by disease onset before age 18, and generally statin-naïve, is a recognized entity (5).

Data on long-term outcomes in anti-HMGCR IMNM are scarce because of the disease’s rarity. A study of 50 patients from our Center published in 2017, found that only 44% of patients reached full strength with immunosuppressive therapy by 4 years (6). Interestingly, younger age at disease onset seemed to correlate with worse outcomes. Other studies have reported that statin-naïve patients tend to have more refractory disease compared to patients with prior statin exposure (7–9). However, given that younger patients are less likely to be prescribed statins, reflecting the increasing incidence of hyperlipidemia with age, the extent to which age and statin exposure independently influence disease outcomes remains unclear.

Here, we extend our previous work with an expanded cohort and an additional decade of follow-up, reporting updated long-term outcomes in patients with anti-HMGCR IMNM from our Myositis Center. The present report is, to our knowledge, the largest cohort of this disease to date. This study aimed to describe long-term outcomes in anti-HMGCR IMNM and delineate the relationship between age at disease onset, statin exposure status, and disease prognosis.

## METHODS

### Study population

Patients evaluated at the Johns Hopkins Myositis Center from 2003 to 2024 who met the 2017 ACR/EULAR myositis classification criteria for polymyositis (10) and had positive testing for anti-HMGCR antibodies were included in this retrospective cohort study. Because anti-HMGCR autoantibodies were first described in 2010 (2), we identified patients evaluated before this date through retrospective testing of stored serum or testing at follow-up visits after the assay became available. Participants provided written informed consent before enrollment in the Johns Hopkins Myositis Research Registry. The study was approved by the Johns Hopkins Institutional Review Board (IRB00235256 and IRB00408028).

### Measures

In this real-world cohort of clinic patients, visits occurred at irregular intervals. Demographic data, including history of statin exposure, age at disease onset, self-reported race, sex, and medication history, and creatine kinase (CK) were extracted from the electronic medical record. Race was grouped into white, black, and other. “Other race” included patients who self-reported as Asian, American Indian or Alaska Native, other, and unrecorded race. Arm abductors and hip flexors are the most commonly affected muscles in anti-HMGCR IMNM and therefore reflect disease activity or damage (11,12). Thus, the outcome of interest was bilateral arm abductor and hip flexor strength, which were assessed at each clinic visit by manual muscle testing on a 10-point scale (hereinafter referred to as MMT2; total score 0-40, worst to best). Values for these two muscle groups were widely available for patients across all visits, as opposed to a full MMT8. Full strength and recovery of strength were defined as reaching an MMT2 of 40. Relapse was defined as a decline in MMT2 to ≤36, i.e. by 10% or more, after previously reaching full strength. The first visit to our center with available MMT2 was defined as the baseline visit and baseline MMT2, respectively.

### Anti-HMGCR ELISA

Anti-HMGCR antibodies were tested using our enzyme-linked immunosorbent assay (ELISA) as previously described (13,14) and were analyzed in all available serum samples from anti-HMGCR-positive subjects. Each 96-well plate included a calibrator serum serially diluted from 1:100 to 1:6400. Patient sera were diluted 1:800, within the linear range of the curve, and tested in duplicate. To minimize inter-assay variability when comparing antibody levels across visits, all samples from a given patient were run on the same plate. Antibody levels were calculated as the ratio of the mean blank-corrected OD of each sample to that of the calibrator at 1:800, which was assigned a value of 1 arbitrary unit.

### Statistical Analysis

Differences in group characteristics were analyzed with the two-sample t-test for normally distributed variables, Wilcoxon rank-sum test for non-normally distributed variables, and chi-square test for categorical variables.

Time-to-event analyses were performed with the Kaplan-Meier method. Univariable and multivariable Cox proportional hazards models were used to calculate hazard ratios (HR) of the primary outcome and selected variables (age at symptom onset, statin exposure, race, sex). All Cox models met the proportional hazards assumption by Schoenfeld residual testing (p > 0.05). Analysis of relapse rate was performed with CK as time-varying exposure (Supplementary Methods). All analyses were performed in R version 4.5.1 (survminer and survival packages).

Linear mixed-effects models (LMMs) were used to analyze MMT2 trajectories over time (lme4 & lmerTest package, R). The primary outcome was MMT2. Models included patient-level random intercepts and random slopes for time from baseline. Fixed effects were age at disease onset, statin exposure, race, sex, and time from symptom onset to baseline visit. Interactions between time × age at onset and time × statin exposure were included to assess for differences in the rate of MMT2 change. The primary analysis included 214 patients with 1395 observations. To improve clinical interpretability of the coefficients, the age of symptom onset was centered at 50 and converted to decades.

The MMT2 score in our study has a ceiling of 40 (full strength), resulting in a left-skewed distribution of observations, as many patients improve toward the ceiling over time with treatment. Therefore, as a sensitivity analysis, the models were refit using generalized linear mixed models with beta distribution (bGLMM) (15) to address potential violations of the normality assumption arising from the bounded and ceiling-clustered distribution of MMT2 scores (glmmTMB package, R) (Supplementary Methods).

### Patient and public involvement

Patients and/or the public were not involved in the design, conduct, reporting, or dissemination plans of this research.

## RESULTS

### Patient characteristics

We identified 228 patients with anti-HMGCR IMNM who were seen at our center between 2003 and 2024. Information on statin exposure was available for 218 patients. Both CK and MMT2 values were documented for 214 of these. Baseline characteristics of the cohort are depicted in Table 1. In total, 77.1% (168/218) were exposed to statins before their diagnosis. Of these, 88.1% (148/168) had received atorvastatin. Thirty-three patients were exposed to more than one statin, including atorvastatin in all cases. The proportion of female patients was higher among statin-naïve patients than statin-exposed patients (70.0% vs. 45.8%, p = 0.004). The percentage of patients who had received statins increased with age (Supplemental Table 1), which was expected and reflects the increased incidence of hyperlipidemia and higher statin prescription rate among older individuals. Only 28.8% (17/59) of patients under the age of 50 at symptom onset had received a statin, compared to 95.0% (151/159) of those aged 50 or older.

**Table 1.** Baseline characteristics of the anti-HMGCR IMNM cohort.

| **Variable** | **Statin-exposed** | **Statin-naive** | **Overall** | **p-value<br>(Statin-exposed vs. -naïve)** |
|---|---|---|---|---|
| **Total** | 168 (77.1%) | 50 (22.9%) | 218 |  |
| **Statin type** |  |  |  |  |
| Atorvastatin | 148 (88.1%) | N/A | 148 (88.1%) |  |
| Never Atorvastatin | 20 (11.9%) | N/A | 20 (11.9%) |  |
| • Simvastatin | 11 (6.5%) | N/A | 11 (6.5%) |  |
| • Lovastatin | 5 (3.0%) | N/A | 5 (3.0%) |  |
| • Rosuvastatin | 4 (2.4%) | N/A | 4 (2.4%) |  |
| **Sex** |  |  |  | **0.004** |
| Male | 91 (54.2%) | 15 (30.0%) | 106 (48.6%) |  |
| Female | 77 (45.8%) | 35 (70.0%) | 112 (51.4%) |  |
| **Age at symptom onset (years)** | 59.8 ± 8.7 | 38.2 ± 14.1 | 54.7 ± 13.7 | **<0.001** |
| **Race** |  |  |  | **0.025** |
| White | 130 (77.4%) | 29 (58.0%) | 159 (72.9%) |  |
| Black | 25 (14.9%) | 14 (28.0%) | 39 (17.9%) |  |
| Other | 13 (7.7%) | 7 (14.0%) | 20 (9.2%) |  |
| **Follow-up (years)** | 2.9 (0.9-7) | 3.3 (0.2-8.7) | 3.1 (0.6-7.7) | 0.722 |
| **Time from symptom onset to first visit (years)** | 2.0 (0.9-3.7) | 2.9 (1.1–8.5) | 2.1 (0.9-4.8) | **0.018** |
| **MMT2 at first visit<br>(range 0-40)** | 32 (23.0-38.0) | 30 (20.0-38.0) | 32 (22.0-38.0) | 0.358 |
| **CK at first visit (U/L)** | 2140 (560-3911) | 1786 (626-5148) | 2105 (560-4493) | 0.935 |
| **No. of therapies (excl. steroids)** | 2 (2–3) | 3 (2–4) | 2 (2-3) | 0.056 |

Values given are mean ± SD for normally distributed continuous variables, or median (IQR) for non-normally distributed continuous variables. “Other” race includes self-reported Asian, American Indian or Alaska Native, other, and unrecorded categories. No. of therapies is the number of distinct immunosuppressive agents other than glucocorticoids received during follow-up. HMGCR, 3-hydroxy-3-methylglutaryl-CoA reductase; IMNM, immune-mediated necrotizing myopathy; CK, creatine kinase; MMT, manual muscle testing

Statin-naïve patients were less often White (58.0% vs. 77.4%) and more often Black (28.0% vs. 14.9%) or of other race (14.0% vs. 7.7%) than statin-exposed patients (p = 0.025). The average age of symptom onset was 54.7 years, with statin-naïve patients being significantly younger than statin-exposed patients (38.2 vs. 59.8 years, p < 0.001). Density graphs of the distribution of age at symptom onset by statin exposure and sex are depicted in Figure 1. The median follow-up time across the cohort was 3.1 years with a median number of six visits (IQR 2-12). Statin-naïve patients had a longer time from symptom onset to the first visit in our center compared to statin-exposed patients (2.9 vs. 2.0 years, p = 0.018). There was a trend towards a higher median number of lifetime steroid-sparing therapies in statin-naïve patients (3 vs. 2, p = 0.056). However, there were no significant differences in overall medication exposures by therapeutic class between statin-naïve and statin-exposed patients (Supplemental Table 2).

**Figure 1.**
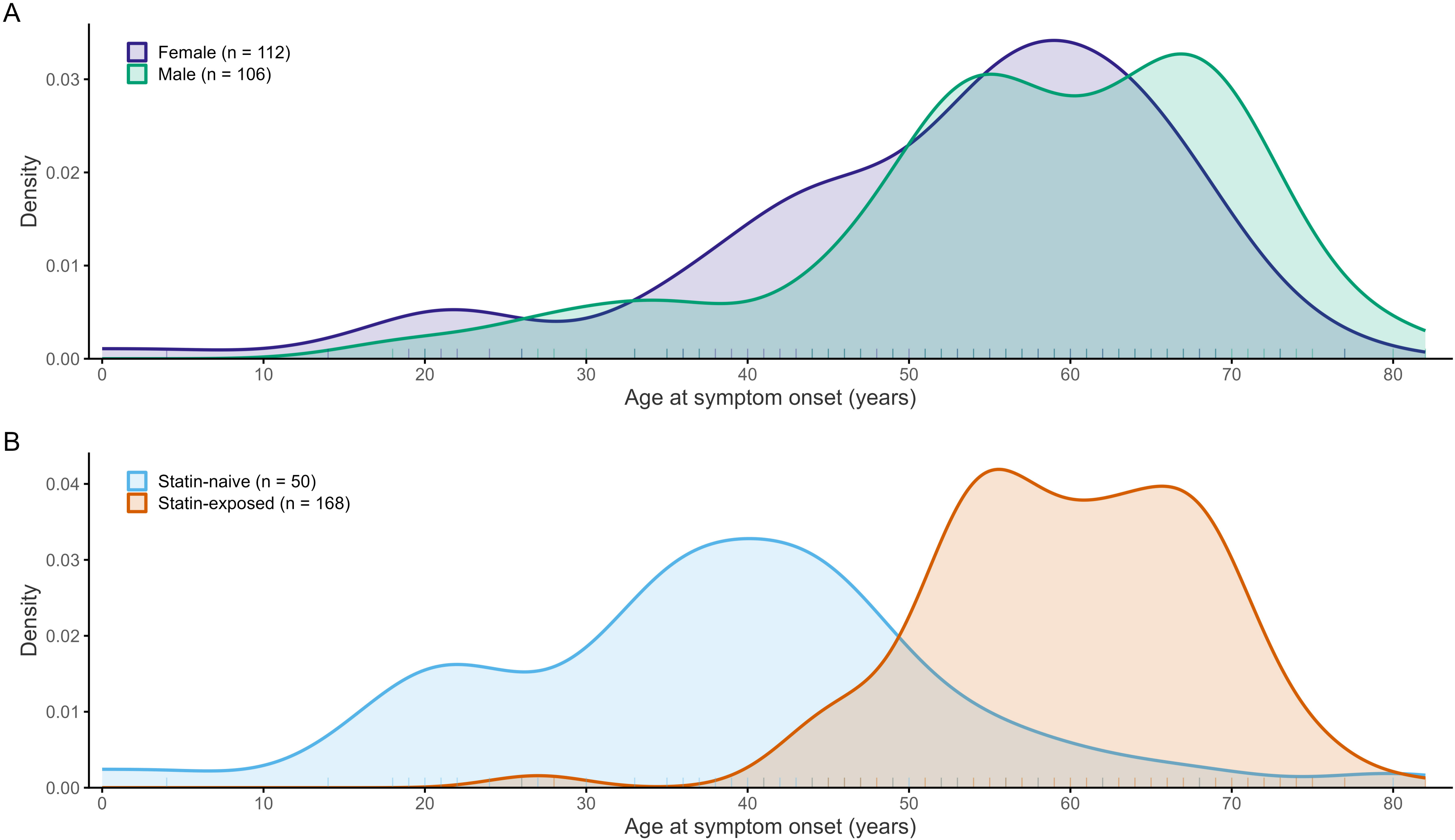
**Distribution of age at symptom onset by statin exposure and sex.** Density plots of age at symptom onset in 218 patients with anti-HMGCR IMNM. **A.** Stratified by sex. **B.** Stratified by statin exposure. Tick marks along the x-axis indicate the age at onset for individual patients.

### Longitudinal strength and CK outcomes

Overall, 54.7% of patients (117/214) reached an MMT2 of 40, corresponding to full strength in shoulder abduction and hip flexion, at least once during follow-up. Full strength was present in 16.8% (36/214) at the baseline visit and in 37.4% (80/214) at the last follow-up. Patients with full strength at the baseline visit had typically been referred for a second opinion or for evaluation of elevated CK. Among patients with abnormal baseline strength who had subsequent follow-up data, 53.6% (81/151) recovered full strength at least once. Of patients with documented full strength and at least one subsequent follow-up visit, 39.8% (41/103) experienced disease relapse, defined as a decline in MMT2 to ≤36 (Figure 2a). After reaching full strength, the Kaplan–Meier estimated probability of remaining without relapse was 79.7% (95% CI 72.2–88.1) at 1 year, 74.0% (65.7–83.4) at 2 years, and 65.2% (55.7–76.3) at 3 years, with marked loss to follow-up at later timepoints.

**Figure 2.**
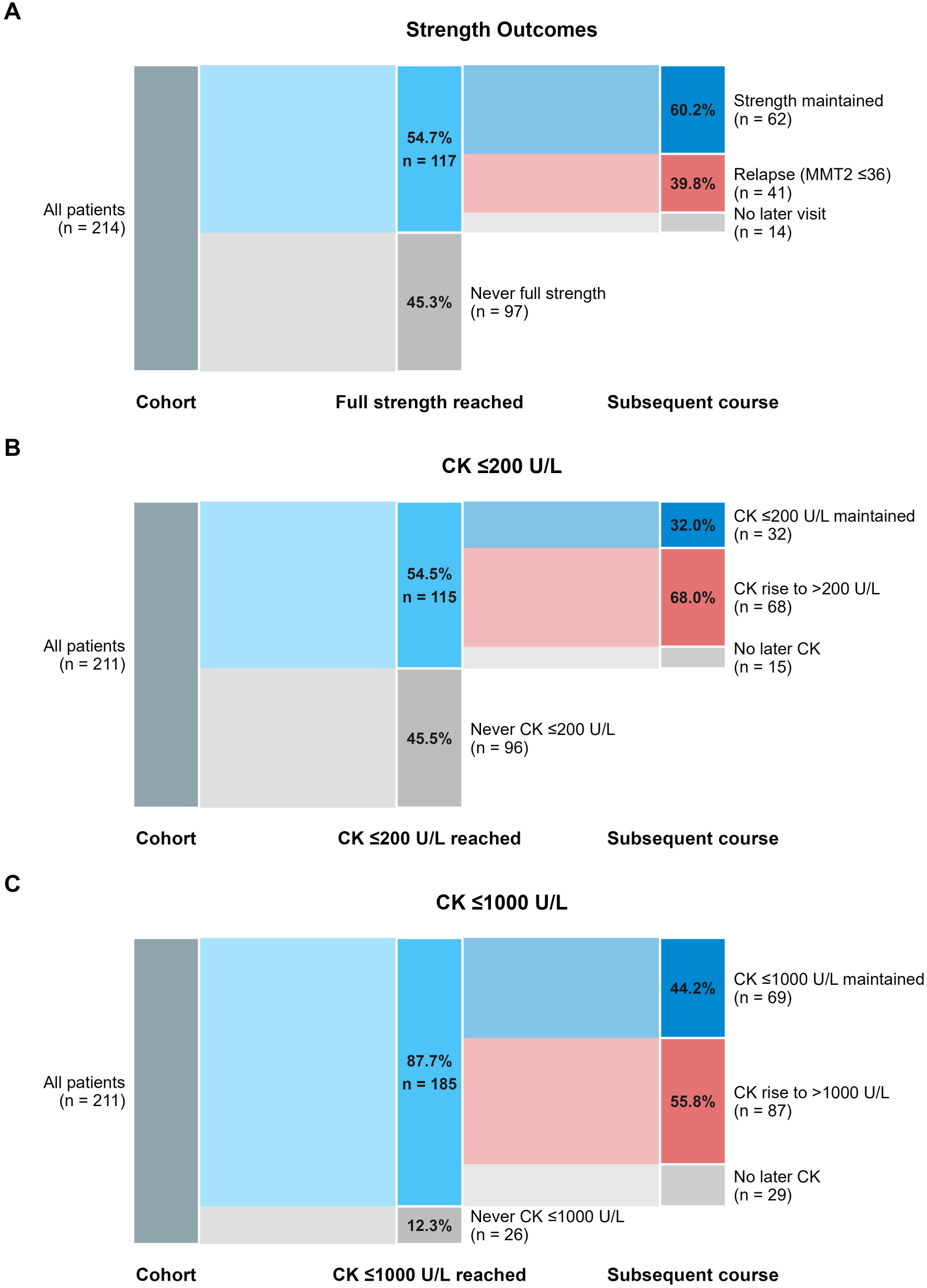
**Sankey plots of long-term outcomes in our anti-HMGCR IMNM cohort. A.** Proportions of patients reaching full strength (MMT2 = 40) and becoming subsequently weak. **B + C.** Proportions of patients reaching a CK ≤ 200 U/L (B) or a CK ≤ 1000 U/L (C) and experiencing a subsequent CK rise above this value. CK: creatine kinase.

Of 211 patients with available CK data from 30 days before the initial visit onward, 87.7% (185/211) achieved a CK ≤1000 U/L at least once during follow-up (Figure 2b+c), while 54.5% (115/211) normalized CK (≤200 U/L) at least once. Baseline CK, defined as a measurement closest to the initial visit within ±30 days, was available for 181 patients. A normal CK was present in 9.9% (18/181) at baseline compared with 37.1% (66/178) at last follow-up. Among patients who reached a normal CK, 68.0% (68/100) had at least one subsequent CK measurement above 200 U/L, suggesting recurrence or worsening of disease activity. Moreover, 55.8% (87/156) of patients who ever reached a CK ≤1000 U/L experienced at least one CK rise above 1000 U/L.

### Association of CK and relapse

We next assessed how different CK levels affect the incidence of relapse in patients who had reached full strength. A most recent CK >1000 U/L was associated with a near 15-fold increased incidence of relapse (IRR 14.98, 95% CI: 4.52-49.62) compared to CK ≤200 U/L (1.0, ref) (Figure 3). Moderate CK elevations between 201 and 1000 U/L were associated with a numerically increased relapse incidence compared to normal CK (IRR 2.42, CI 0.67-8.67), although this did not reach statistical significance. When CK was analyzed as a continuous variable, higher CK levels were independently associated with an increased risk of relapse, with each doubling of CK at the time of recovery associated with a 55% higher hazard of relapse (HR 1.55, 95% CI: 1.18–2.03) and each doubling of the most recent CK level relative to CK at recovery associated with a 113% higher hazard of relapse (HR 2.13, 95% CI: 1.71–2.65), after adjusting for statin exposure, age at onset, and sex (Supplemental Figure 1).

**Figure 3.**
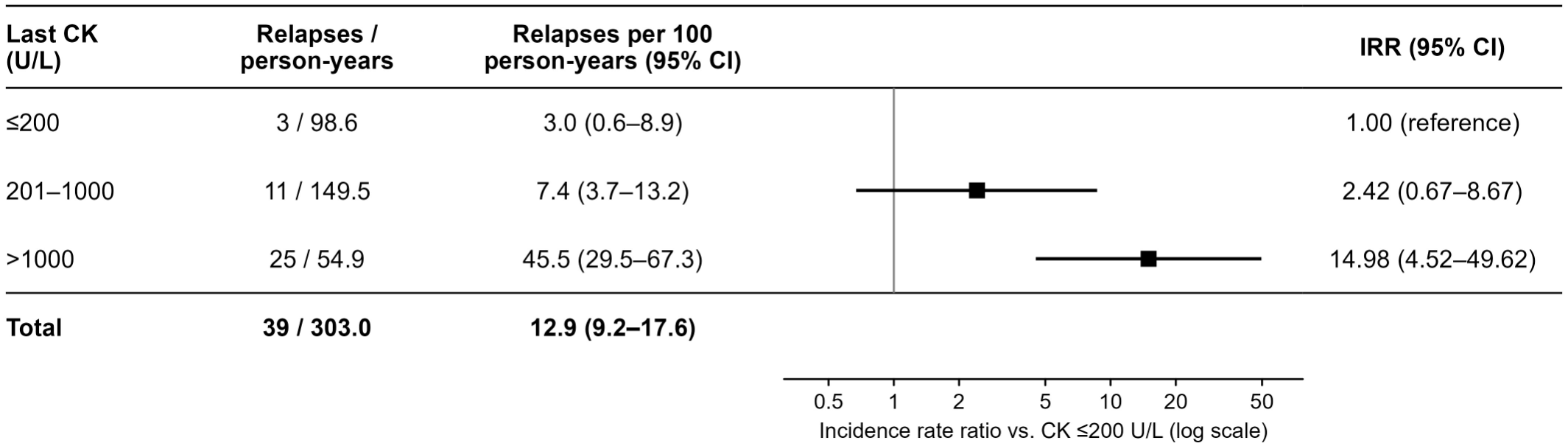
**Relapse rate in patients with full strength by most recent creatine kinase level.** Relapses were defined as a decline in MMT2 to ≤36. Squares show incidence rate ratios (IRRs) compared with CK ≤200 U/L, and horizontal lines show 95% confidence intervals on a log scale. CK: creatine kinase.

### Patients off immunosuppression

Only 7.6% (16/210) of patients with available medication data were off all immunosuppressive drugs at the last follow-up. Of these, 18.8% (3/16) were statin-naïve and 50.0% (8/16) were female. Their mean age at onset was 58.9 years, with a range of 40-70 years. The median disease duration when achieving a drug-free state was 4.0 years (IQR 3.0 – 7.6) and the median time from drug-free state to last follow-up was 2.1 years (IQR 0.7 – 4.0). At the last follow-up, their median MMT was 40 (IQR 36-40) and median CK was 106 U/L (IQR 79-399), with four patients having a CK of ≥500. Among 10 patients with paired anti-HMGCR titers available before and after drug discontinuation, the last titer had fallen ≥30% from the previous peak in six (-32.5% to -77.0%), was essentially unchanged (±5%) in three, and rose by 28% in one. All four patients with stable or rising titers had full strength at last follow-up, and two had CK ≤200 U/L.

### Older age at disease onset is associated with recovery, independent of prior statin exposure

To differentiate the effects of statin exposure status and age at symptom onset on longitudinal strength outcomes, we conducted a time-to-event analysis to assess potential confounding between these factors. After excluding patients with an MMT2 total of 40 at baseline and those without post-baseline follow-up, 151 were eligible for this analysis. Seventy-nine patients (52.3%) reached an MMT2 of 40 within five years of the baseline visit (Supplemental Figures 2 and 3a). Most patients (92.4%, 73/79) who recovered full strength did so within the first two years of follow-up. In a sensitivity analysis with maximum follow-up, only two patients recovered full strength after more than 5 years, indicating that the majority of patients with the potential for full recovery achieve this early in their disease (Supplemental Figure 3b).

Recovery of full strength differed significantly by statin exposure status (p = 0.0055; Figure 4a). Among the statin-exposed patients, 58.5% (69/118) reached an MMT2 of 40, compared with only 30.3% (10/33) of statin-naive patients. The cumulative incidence of reaching full strength at one year was 49.4% (95% CI 39.0–58.0) in statin-exposed patients versus 23.9% (6.7–37.9) in statin-naive patients, and the separation widened over follow-up. At five years, cumulative incidence was 66.6% (55.6–74.9) in statin-exposed patients compared with 35.3% (14.9–50.9) in statin-naive patients. Median time to MMT2 of 40 was 1.05 years (95% CI 0.90–2.05) among statin-exposed patients, whereas the median time was not reached among statin-naïve patients, as fewer than half regained full strength during follow-up.

**Figure 4.**
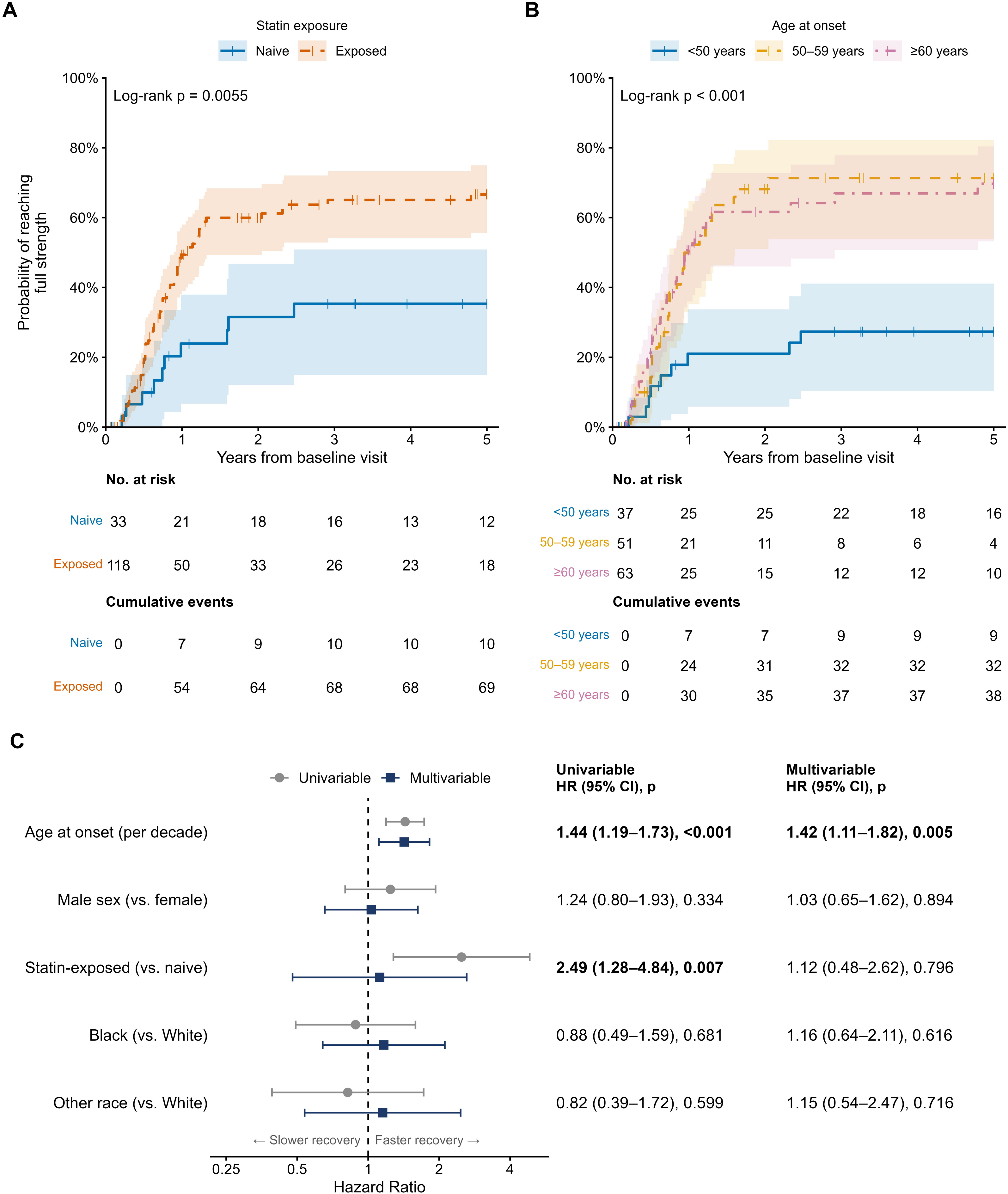
**Recovery of full strength after the baseline visit.** Kaplan–Meier estimates of the cumulative probability of reaching full strength within 5 years of follow-up. **A.** Statin-exposed versus statin-naïve patients. **B.** Patients grouped by age at symptom onset: <50 years, 50–59 years, and ≥60 years. Shaded areas indicate 95% confidence intervals; vertical tick marks indicate censored observations. C. Cox proportional hazards models of time from baseline visit to recovery of full strength. Forest plot depicts hazard ratios (HR) and confidence intervals (CI).

Recovery of full strength also differed significantly across age groups (p < 0.001; Figure 4b). Patients with onset before age 50 were substantially less likely to reach full strength than older patients; the cumulative incidence at one year was 21.0% (95% CI 5.9–33.7) in the <50 group, compared with 52.2% (35.2–64.8) in the 50–59 group and 50.6% (36.0–61.9) in the ≥60 group. This separation persisted throughout follow-up, with five-year cumulative incidences of 27.3% (10.3–41.1), 71.3% (53.8–82.2), and 69.7% (53.2–80.4), respectively. Median time to MMT2 of 40 was 1.0 (0.75 – 1.6) years in the 50–59 group and 0.98 (0.80-2.9) years in the ≥60 group, and was not reached in the <50 group. When switching from separation by statin exposure to age group, 18.2% (6/33) of the individuals in the statin-naive group were included in one of the older age groups and 8.5% (10/118) of the statin-exposed individuals were included in the younger age group. Only nine of 37 patients with onset before age 50 reached full strength. All nine had disease onset between ages 40 and 49, and no patient with onset before age 40 reached full strength during follow-up (Supplemental Table 3).

Given that younger patients are less likely to receive statins by virtue of their age, we next investigated whether the relationship between statin exposure and strength is confounded by age using Cox proportional hazards models (Figure 4c). In the univariable models, both older age at disease onset (HR 1.44 per decade, p < 0.001) and statin exposure (HR 2.49, p = 0.007) were individually associated with a higher rate of recovery to full strength within 5 years of the baseline visit. There was no significant difference between male and female sex or race.

In the multivariable model, which included age at disease onset, statin exposure, sex, and race, older age at disease onset (HR 1.42 per decade, p = 0.005) remained the sole significant predictor of recovery to full strength, whereas statin exposure was no longer significantly associated with the outcome (HR 1.12, p = 0.796). Sex and race were not associated with better recovery in the adjusted model. These results indicate that younger anti-HMGCR IMNM patients are less likely to recover full strength, independent of prior statin exposure.

### Older age at onset is associated with improved MMT2 trajectories

To assess the association of age at symptom onset and statin exposure with longitudinal MMT2 trajectories, we employed linear mixed-effects models (Table 2). In the unadjusted statin exposure model, patients who were statin-exposed had, on average, a 2.93-point higher MMT2 than statin-naïve patients (p=0.015), whereas their slope did not differ. In the unadjusted model for age of symptom onset, every decade above 50 years was associated with a 0.89-point higher average MMT2 (p = 0.017) and 0.48 points/year of faster improvement (p =0.001). When adjusting for both statin exposure and age, only the faster improvement of older patients remained statistically significant (0.56 MMT2/year per older decade, p=0.004), whereas the association of statin exposure and baseline MMT2 was no longer significant (1.84, p=0.253). In the full model, which additionally adjusted for sex, race, and time from symptom onset to the first visit, the sole significant predictor remained the interaction between time and age of onset (0.56 MMT2/year per older decade, p=0.004). Overall, these results demonstrate that older patients improve their MMT2 faster than younger patients, independent of statin exposure status, sex, race, or time from symptom onset to the first visit in our center.

**Table 2.** Linear mixed-effects models of MMT2 trajectory over the first five years of follow-up.

| **Parameter** | **Model 0<br>Intercept only** | **Model 1<br>Time only** | **Model 2<br>Statin exposure** | **Model 3<br>Age of onset** | **Model 4<br>Both predictors** | **Model 5<br>Fully adjusted** |
|---|---|---|---|---|---|---|
| **Fixed Effects** |  |  |  |  |  |  |
| Intercept | 32.63 (0.51)**<br>p < 0.001 | 31.71 (0.51)**<br>p < 0.001 | 29.45 (1.05)**<br>p < 0.001 | 31.27 (0.53)**<br>p < 0.001 | 30.04 (1.20)**<br>p < 0.001 | 29.96 (1.40)**<br>p < 0.001 |
| Time from baseline (years) | — | 0.86 (0.21)**<br>p < 0.001 | 0.22 (0.45)<br>p = 0.618 | 0.63 (0.21)*<br>p = 0.004 | 0.92 (0.49)<br>p = 0.066 | 0.92 (0.49)<br>p = 0.064 |
| Age at onset (per decade, centered at 50) | — | — | — | 0.89 (0.37)*<br>p = 0.017 | 0.51 (0.49)<br>p = 0.300 | 0.54 (0.55)<br>p = 0.331 |
| Statin exposure (yes vs. no) | — | — | 2.93 (1.20)*<br>p = 0.015 | — | 1.84 (1.60)<br>p = 0.253 | 1.69 (1.64)<br>p = 0.303 |
| Race — Black vs. White | — | — | — | — | — | −0.34 (1.30)<br>p = 0.796 |
| Race — Other vs. White | — | — | — | — | — | −0.86 (1.70)<br>p = 0.613 |
| Biological sex (male vs. female) | — | — | — | — | — | 0.34 (0.98)<br>p = 0.729 |
| Time from symptom onset to baseline visit (years) | — | — | — | — | — | 0.04 (0.12)<br>p = 0.721 |
| Time × Age at onset (per decade of age) | — | — | — | 0.48 (0.14)*<br>p = 0.001 | 0.56 (0.19)*<br>p = 0.004 | 0.56 (0.19)*<br>p = 0.004 |
| Time × Statin exposure | — | — | 0.82 (0.50)<br>p = 0.108 | — | −0.42 (0.65)<br>p = 0.517 | −0.43 (0.65)<br>p = 0.508 |
| **Model Fit** |  |  |  |  |  |  |
| Observations | 1,395 | 1,395 | 1,395 | 1,395 | 1,395 | 1,395 |
| Patients | 214 | 214 | 214 | 214 | 214 | 214 |
| ICC | 0.57 | 0.62 | 0.61 | 0.61 | 0.61 | 0.61 |
| **Random Effects (SD)** |  |  |  |  |  |  |
| Random intercept SD | 6.75 | 6.51 | 6.40 | 6.41 | 6.40 | 6.46 |
| Random slope SD (time) | — | 1.93 | 1.96 | 1.89 | 1.89 | 1.89 |
| Residual SD | 5.81 | 5.14 | 5.14 | 5.15 | 5.15 | 5.15 |

Values are the MMT2 regression coefficient (β) (standard error) and p-value. Age at onset is centered at 50 years and expressed per decade. Time coefficients are the annual change in MMT2 total score; in models with interaction terms, they apply to the reference group (statin-naive patients and/or patients with onset at 50 years of age. MMT: manual muscle testing; ICC: intraclass correlation coefficient; SD: standard deviation.
\* p < 0.05; \*\* p < 0.001

In sensitivity analyses including up to 10 years of follow-up and all follow-up visits (maximum 19 years), the only significant predictor of improvement was the age at symptom onset, which was associated with a steeper MMT2 slope. When using a spline function at 2 years of follow-up, it became evident that the most improvement occurs between 0-2 years with older patients improving by an additional 0.93 MMT2/year per decade above the age of 50 (p<0.001) (Supplemental Table 4).

In additional sensitivity analyses using bGLMM to account for non-normal distribution of MMT2 values, the predicted observations of the beta distribution approximated the true MMT2 observations better than the linear mixed-effects models (Supplemental Figure 4). In the fully adjusted bGLMM, only time from baseline (p = 0.031) and the interaction between age of onset and time (p=0.005) remained statistically significant (Supplemental Table 5). These findings support that older patients improve their MMT2 faster than younger patients, independent of prior statin exposure, when controlling for ceiling effects and non-normal distribution of MMT2.

### Relationship between autoantibody titers and age at disease onset

Next, we assessed whether poorer outcomes in younger patients may be related to higher anti-HMGCR autoantibody titers. In total, we measured 844 samples from 199 patients with in-house anti-HMGCR ELISA. Of these, 168 patients had data on age of onset and the first visit date. Anti-HMGCR titers positively correlated with concomitant CK levels (Spearman ρ = 0.482, P <0.001) and negatively correlated with concomitant MMT2 (Spearman ρ =-0.346, P <0.001) (Figure 5).

**Figure 5.**
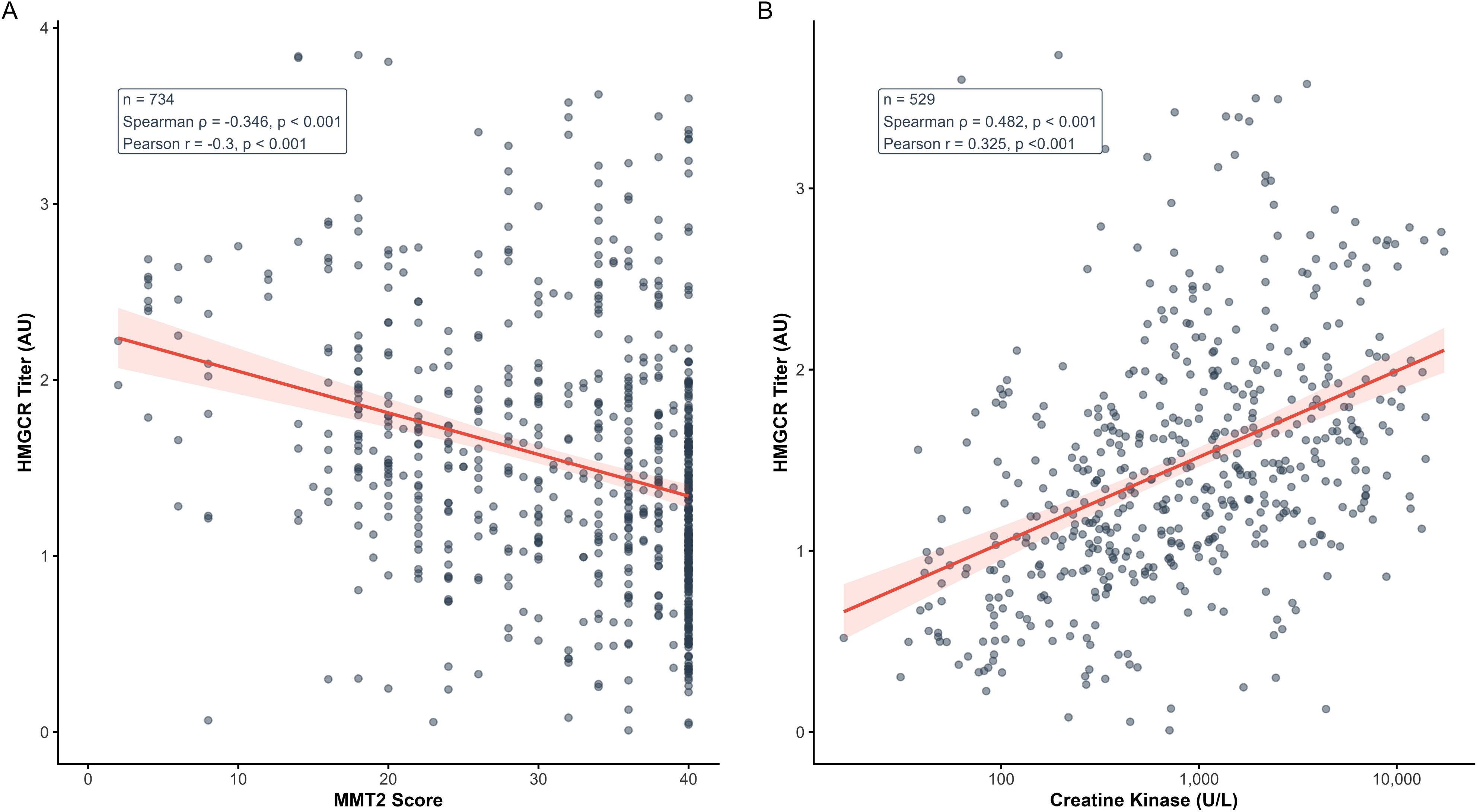
**Association of anti-HMGCR autoantibody titers with creatine kinase levels and muscle strength.** Each point represents a paired measurement of anti-HMGCR titer and MMT2 (A) or of anti-HMGCR titer and creatine kinase (B) obtained within a 4-week window. CK is plotted on a logarithmic (log10) scale. Red lines show linear regression fits with 95% confidence intervals (shaded). AU, arbitrary units.

The mean first available titer did not differ between statin-naïve and statin-exposed patients (1.62 vs. 1.48 AU, p = 0.362) or patients <50 vs. ≥50 years at disease onset (1.60 vs. 1.47, p = 0.329). Using a simple linear regression, the first anti-HMGCR titers were 0.1 AU lower per older decade of onset (p=0.017). To assess whether this age effect on titers remained robust across repeated measures, we used linear mixed-effects models to assess the influence of sex, race, statin exposure, and age at onset on anti-HMGCR titer trajectories within the first 5 years of follow-up (Supplemental Table 6). In the univariable model, older age of onset was associated with, on average,-0.10 AU lower titers for every decade of onset above age 50 (p=0.018). Titer trajectories did not vary over time based on age at disease onset (0.01 AU/year, p=0.234). The fixed effect of age on anti-HMGCR titers was lost when adjusted for statin exposure, sex, and race. In the full model, only male sex (-0.27 AU, p=0.022) and other race (+0.60 AU, p=0.004) were significantly associated with the average titers, but not with changes in slope. Overall, these findings suggest that age at disease onset does not have a significant association with long-term anti-HMGCR titer trajectories.

## DISCUSSION

Anti-HMGCR IMNM is a relatively recently recognized disease. Autoantibodies against a 200/100 kDa antigen in IMNM were first described by our group in 2010, which was then identified as HMGCR in 2011 (2,13). Data on long-term outcomes are limited, in part due to the rarity of this disease. To our knowledge, this is the largest cohort of patients with anti-HMGCR IMNM reported to date, comprising 218 patients, all of whom were seen at a single tertiary referral center in the United States. In this longitudinal real-world cohort study, we found that younger, statin-naïve anti-HMGCR IMNM patients are less likely to recover their full strength than their older, statin-exposed counterparts. Based on our multivariable models, we demonstrated that this effect is due to younger age, not statin exposure or lack of it. Interestingly, this echoes outcomes from anti-SRP IMNM, where younger age of disease onset is also associated with worse outcomes (16). Additionally, it corroborates our earlier smaller report of 50 anti-HMGCR IMNM patients, where younger age of onset predicted worse outcomes (6).

We found that a most recent CK level >1000 U/L during follow-up was associated with a strongly elevated incidence of disease relapse in patients who had reached full strength, compared to CK ≤200 U/L. In contrast, moderate CK elevations (201–1000 U/L) were not significantly associated with an increased incidence of relapse, although a clinically meaningful increase in risk cannot be excluded. These findings suggest that CK >1000 U/L may represent an important threshold for identifying patients at a particularly high risk of relapse, while the clinical significance of moderate CK elevations remains uncertain. Importantly, our findings also highlight the relevance of CK trends following strength recovery. Each doubling of CK relative to the level at recovery was associated with a more than twofold higher hazard of relapse, suggesting that rising CK levels may be clinically relevant even before reaching 1000 U/L. Together, these findings support monitoring both absolute CK levels and changes from the level at strength recovery when assessing relapse risk and considering treatment adjustments. Maintaining a CK <1000 may attenuate the risk of relapse in patients who have achieved full strength.

The previously largest published cohort of anti-HMGCR IMNM patients was an international multi-site study that included patients from the UK and Australia, reporting 109 cases (17). At the time of the latest clinical follow-up in the UK/Australian cohort, 46.2% had reached normal strength and 47.6% had reached a normal CK in their cohort. This is similar to our findings, where 54.7% reached full strength, and 54.5% reached normal CK during follow-up. Overall, it seems that only around half of anti-HMGCR IMNM patients reach full strength, which can be due to ongoing muscle inflammation, irreversible muscle damage or both. Nearly all our patients (92%) who recovered full strength achieved this within the first two years of follow-up. These findings suggest that the window for regaining normal strength is limited, possibly because of progressive muscle atrophy with prolonged active disease. In our cohort, roughly 39.8% of patients had a decline in strength by ≥10% after achieving full strength, consistent with a high risk of disease flares. Only 7.6% of our patients were able to come off immunosuppressive drugs, underscoring the chronic nature of this disease and the need for long-term therapy.

Atorvastatin was the most prevalent statin among patients with prior statin exposure in the UK/Australian cohort, similar to our US cohort (76% vs. 88%). Atorvastatin represents 36% of prescribed statins in the US (18), 50% of statins in England (19), and 44.6% in Australia (20). While high-intensity statin regimens carry an increased risk of non-immune muscle adverse events, such as weakness and pain, a recent meta-analysis found no difference in these events for different types of statins (21). However, the proportion of atorvastatin-exposed anti-HMGCR IMNM patients exceeds the atorvastatin prescription rates in all three countries, suggesting a unique pathomechanism that may increase the risk for anti-HMGCR autoantibody formation with this specific drug. Future mechanistic studies are needed to understand why atorvastatin seems to carry an increased risk of developing anti-HMGCR IMNM compared to other statins.

Statin-naïve patients represent a substantial proportion of anti-HMGCR IMNM patients, though this varies by cohort. The UK/Australian cohort had a smaller proportion of statin-naïve patients (7.3%, 8/109) compared to our cohort (22.9%, 50/218). Statin exposure is generally less common in Asian cohorts, ranging between 0-59% (3). Anti-HMGCR IMNM is associated with the HLA allele DRB1*11:01 in adult patients (22) and with DRB1*07:01 in pediatric patients (5), indicating a genetic predisposition. In predisposed individuals without statin exposure, however, the trigger for disease remains unclear. Natural HMGCR inhibitors, such as puh er tea, red yeast rice, or certain mushrooms are suspected as potential triggers (3,4), but other yet unidentified factors may also contribute.

A strength of our study is the consistency of findings across several statistical approaches. The apparently worse outcomes of statin-naïve patients were confounded by age, as younger patients are less likely to have been prescribed statins. In the Cox proportional hazards models, linear mixed-effects models, and bGLMM, the effect of statin exposure on MMT2 outcomes became insignificant after adjusting for age. Age at disease onset remained the sole significant predictor of outcomes in all models. We therefore provide substantial data showing that younger patients with anti-HMGCR IMNM have poor outcomes, particularly if diagnosed before the age of 50.

The reasons for this counterintuitive trend remain unknown and are likely multifactorial. Several hypotheses can be made to explain this phenomenon. First, younger patients often have a longer time from symptom onset to the diagnosis of anti-HMGCR IMNM than older patients, likely because physicians do not suspect this typically statin-associated disease in a young patient. This situation can lead to delays in treatment and to accumulation of muscle damage. However, time from symptom onset to the first visit was not associated with MMT2 trajectories in our mixed-effects models, suggesting that patient-intrinsic factors are more likely to play a role. Second, age-related changes in the immune system result in reduced immune responsiveness. This is, for example, observed in systemic lupus erythematosus, where patients with older age of onset have a higher rate of remission (23). It is therefore conceivable that younger IMNM patients have a more robust autoimmune response than older patients, leading to more aggressive disease. Third, HMGCR has the highest expression levels on regenerating muscle fibers (1). Given that young individuals have a higher rate of muscle fiber regeneration (24), it is possible that this process inadvertently leads to higher expression of HMGCR, resulting in increased antibody-antigen binding, and subsequently more active disease. Based on our adjusted mixed-effects model, we did not find evidence that younger patients had higher longitudinal autoantibody titers after adjustment for other factors, suggesting that differences in antibody levels do not account for their worse outcomes.

Our study has several limitations. As a large tertiary referral center, we cannot rule out the possibility that a disproportionate number of refractory patients were seen at our center, whereas patients with good response to treatment might not be referred. We used the strength of bilateral arm abductors and hip flexors as a surrogate outcome for overall muscle strength. These muscle groups were readily available at all visits and are the most commonly affected muscle groups involved in IMNM. This does not account for changes in other muscle groups. However, since IMNM preferentially targets proximal muscles, we believe that our 40-point MMT2 is a reasonable measure of weakness in this population. MMT is subject to ceiling effects and some subjectivity. Patients were generally seen by the same physician during follow-up visits, making serial measurements comparable for an individual patient. Our mixed-effects models which include MMT2 measurements of 1395 visits, account for between-patient variability and corroborate the worse outcomes with younger age seen in the time-to-event analysis. Our study was treatment-agnostic and aimed to assess the long-term disease course of anti-HMGCR IMNM under real world treatment conditions. Differences in the use of certain medications, for example IVIG, across centers and countries could lead to differential treatment outcomes in other cohorts. At our center, the most used medications were prednisone, IVIG, and methotrexate. Longitudinal outcomes for patients might improve in the future with the advent of targeted therapies for IMNM, such as FcRn-receptor inhibitors (25) or the use of novel B cell depletion therapies like CAR-T cells directed against CD19 and/or BCMA (26).

In summary, we describe longitudinal outcomes of the largest anti-HMGCR IMNM cohort to date. Despite treatment, only half of patients recovered their strength during follow-up, and younger age at disease onset was associated with worse long-term outcomes, independent of prior statin exposure. These findings highlight the substantial disease burden of anti-HMGCR IMNM and underscore the need for better understanding of its pathophysiology and more effective treatment strategies to improve long-term outcomes, especially in young patients at increased risk of persistent weakness.

## Contributors

Conceptualization: MG, EK, MRB, LCS, ET

Methodology: MG, EK, MRB, LCS, ET

Formal analysis: MG, MRB

Investigation: MG, EK, MRB, PG, JJP, CM, JA, BA, TK, ALM, LCS, ET

Resources: LCS, ET

Writing – original draft: MG, ET

Writing – review and editing: MG, EK, MRB, PG, JJP, CM, JA, BA, TK, ALM, LCS, ET

Supervision: LCS, ET

## Declaration of generative AI and AI-assisted technologies in the manuscript preparation process

During the preparation of this work, the authors used Claude Opus 5.4 (Anthropic) to assist with code development in R. After using this tool/service, the authors reviewed and edited the content as needed and take full responsibility for the content of the published article.

## Data Availability

All data produced in the present study are available upon reasonable request to the authors

## Acknowledgments

We sincerely thank the patients and their families for their participation in this study and for generously contributing their blood samples and clinical information to advance research in anti-HMGCR IMNM. We thank Will Kelly for data management support. We also gratefully acknowledge the research coordinators and clinical and research fellows who contributed to patient recruitment, data collection, and organization of clinical information. Their dedication and efforts were invaluable to the completion of this study.

