## Supplementary Material for "Long-term outcomes in anti-HMGCR immune-mediated necrotizing myopathy"

### Supplemental Methods

#### Generalized linear mixed models with beta distribution

The use of bGLMM has garnered attention in the last 15 years for the analysis of clinical outcome scores due to its ability to approximate a beta distribution, i.e. a proportion between 0 and 1, over skewed bounded observations that do not meet normal distribution assumptions (Hunger, et al. BMC Med Res Methodol. 2012). The MMT2 score in our study has a ceiling of 40 (full strength), resulting in a left-skewed distribution of observations, as many patients improve toward the ceiling over time with treatment. Therefore, as a sensitivity analysis, we refit our mixed-effects models using bGLMM (glmmTMB package, R). Because bGLMM requires outcomes strictly between 0 and 1, MMT2 scores were rescaled to the unit interval (MMT2/40), with boundary values (exact 0 or 40) nudged by 0.005 (i.e., mapped to 0.005 and 0.995, respectively. bGLMM used a logit link function and identical random effects structure with corresponding covariates to the linear models. Since bGLMM coefficients are on the logit scale and not directly interpretable in MMT2 units, the main focus of the sensitivity analysis was to evaluate the significance of covariate-outcome relationships and compare them to the linear mixed-effects models.

#### Analysis of CK and relapse risk

Among patients who first achieved full strength (MMT2 = 40), time to observed relapse was defined from the date of first full strength to the first subsequent MMT2 ≤36; patients without relapse were censored at their last recorded post-baseline MMT2 assessment. CK was analyzed as a time-varying continuous exposure in start-stop Cox proportional-hazards models using `survival::coxph` in R. CK was log2-transformed as log2(CK + 1), such that the CK hazard ratio represents the relative hazard associated with an approximate doubling of CK. The model included both baseline log2(CK + 1) and the time-varying change in log2(CK + 1) from baseline, thereby distinguishing between-patient differences in CK at full strength from within-patient CK changes during follow-up. Models were adjusted for baseline statin use, biological sex, and age at onset, with robust sandwich standard errors clustered by patient. The primary analysis required a baseline CK measurement within 90 days before or on the full-strength date. CK measurements obtained on the relapse/censoring date were excluded from prediction of that event.

For clinical description, crude observed relapse incidence rates were calculated across time-varying CK bands as the number of observed relapses divided by total person-years contributed while patients were in each CK band. A patient could contribute follow-up time to more than one CK band as CK changed over time. Incidence rates were reported per 100 person-years with exact Poisson 95% confidence intervals.

### Supplemental Figures and Tables

**Supplemental Table 1.** Distribution of age at symptom onset, statin exposure, and sex by decade of life

| Age at onset (years) | Patients | % of cohort | Statin-exposed, n | Statin-exposed, % | Female, % |
| --- | --- | --- | --- | --- | --- |
| 0–9 | 1 | 0.5 | 0 | 0.0 | 100.0 |
| 10–19 | 3 | 1.4 | 0 | 0.0 | 66.7 |
| 20–29 | 10 | 4.6 | 2 | 20.0 | 60.0 |
| 30–39 | 15 | 6.9 | 0 | 0.0 | 53.3 |
| 40–49 | 30 | 13.8 | 15 | 50.0 | 70.0 |
| 50–59 | 70 | 32.1 | 65 | 92.9 | 51.4 |
| 60–69 | 70 | 32.1 | 68 | 97.1 | 50.0 |
| 70–79 | 17 | 7.8 | 17 | 100.0 | 17.6 |
| 80–89 | 2 | 0.9 | 1 | 50.0 | 0.0 |
| **Total** | **218** | **100.0** | **168** | **77.1** | **51.4** |

Values are the number of patients or percentages.

**Supplemental Table 2.** Lifetime exposure to immunosuppressive drugs

| Medication (%) | All patients<br>(N = 210) | Statin-naive<br>(n = 50) | Statin-exposed<br>(n = 160) | p-value |
|---|---|---|---|---|
| ***Glucocorticoids*** | | | | |
| Prednisone | 186 (88.6) | 46 (92.0) | 140 (87.5) | 0.46 |
| Methylprednisolone | 37 (17.6) | 10 (20.0) | 27 (16.9) | 0.67 |
| ***Intravenous immunoglobulin*** | 153 (72.9) | 37 (74.0) | 116 (72.5) | >0.99 |
| ***Conventional synthetic immunosuppressants*** | | | | |
| Methotrexate | 144 (68.6) | 40 (80.0) | 104 (65.0) | 0.055 |
| Azathioprine | 77 (36.7) | 21 (42.0) | 56 (35.0) | 0.40 |
| Mycophenolate mofetil | 63 (30.0) | 21 (42.0) | 42 (26.3) | 0.051 |
| Tacrolimus | 9 (4.3) | 4 (8.0) | 5 (3.1) | 0.22 |
| Ciclosporin | 6 (2.9) | 2 (4.0) | 4 (2.5) | 0.63 |
| Cyclophosphamide | 2 (1.0) | 2 (4.0) | 0 | 0.056 |
| ***Biologic and targeted synthetic agents*** | | | | |
| Rituximab | 61 (29.0) | 16 (32.0) | 45 (28.1) | 0.60 |
| Tofacitinib | 3 (1.4) | 0 | 3 (1.9) | >0.99 |
| Infliximab | 2 (1.0) | 1 (2.0) | 1 (0.6) | 0.42 |
| Etanercept | 1 (0.5) | 0 | 1 (0.6) | >0.99 |

anti-HMGCR, anti–3-hydroxy-3-methylglutaryl–coenzyme A reductase; IMNM, immune-mediated necrotizing myopathy.

Values are the number (%) of patients who received each therapy at any time before or during follow-up. Patients could receive more than one therapy. P-values compare statin-naive with statin-exposed patients by Fisher’s exact test.

**Supplemental Table 3.** Patients with baseline weakness who reach full strength during five years of follow-up

| Age at onset (decade) | Patients n | % of cohort | Reached full strength, n | % reaching full strength | % statin-exposed |
|---|---|---|---|---|---|
| 0–9 | 1 | 0.7 | 0 | 0 | 0 |
| 10–19 | 2 | 1.3 | 0 | 0 | 0 |
| 20–29 | 6 | 4.0 | 0 | 0 | 16.7 |
| 30–39 | 7 | 4.6 | 0 | 0 | 0 |
| 40–49 | 21 | 13.9 | 9 | 42.9 | 42.9 |
| 50–59 | 51 | 33.8 | 32 | 62.7 | 92.2 |
| 60–69 | 50 | 33.1 | 31 | 62.0 | 96.0 |
| 70–79 | 12 | 7.9 | 7 | 58.3 | 100 |
| 80–89 | 1 | 0.7 | 0 | 0 | 100 |
| **Total** | **151** | **100** | **79** | **52.3** | **78.1** |

Table includes patients with an MMT2 of < 40 at the baseline visit. Full strength was defined as an MMT2 of 40 at any visit within 5 years of the baseline visit.

**Supplemental Table 4.** Sensitivity analysis of linear mixed-effects models of MMT trajectory across different follow-up windows and with spline modeling of time

| Parameter | Model 1<br>≤ 5 years | Model 2<br>≤ 10 years | Model 3<br>All follow-up | Model 4<br>Time spline,<br>all follow-up |
|---|---|---|---|---|
| **Fixed Effects** | | | | |
| Intercept | 29.96 (1.40)**<br>$p < 0.001$ | 30.55 (1.39)**<br>$p < 0.001$ | 30.28 (1.39)**<br>$p < 0.001$ | 29.06 (1.20)**<br>$p < 0.001$ |
| Time from baseline (years) | 0.92 (0.49)<br>$p = 0.064$ | 0.25 (0.29)<br>$p = 0.400$ | 0.34 (0.26)<br>$p = 0.188$ | — |
| Time, years 0–2 | — | — | — | 2.26 (0.51)**<br>$p < 0.001$ |
| Time, years > 2 | — | — | — | –0.42 (0.25)<br>$p = 0.093$ |
| Age at onset (per decade, centered at 50) | 0.54 (0.55)<br>$p = 0.331$ | 0.74 (0.54)<br>$p = 0.175$ | 0.75 (0.54)<br>$p = 0.168$ | 0.33 (0.50)<br>$p = 0.503$ |
| Statin exposure (yes vs. no) | 1.69 (1.64)<br>$p = 0.303$ | 1.29 (1.60)<br>$p = 0.421$ | 1.77 (1.60)<br>$p = 0.269$ | 1.96 (1.60)<br>$p = 0.222$ |
| Race — Black vs. White | –0.34 (1.30)<br>$p = 0.796$ | –0.25 (1.32)<br>$p = 0.849$ | –0.34 (1.33)<br>$p = 0.796$ | — |
| Race — Other vs. White | –0.86 (1.70)<br>$p = 0.613$ | –0.77 (1.73)<br>$p = 0.656$ | –0.69 (1.74)<br>$p = 0.691$ | — |
| Biological sex (male vs. female) | 0.34 (0.98)<br>$p = 0.729$ | 0.42 (1.00)<br>$p = 0.678$ | 0.45 (1.00)<br>$p = 0.658$ | — |
| Time from symptom onset to baseline visit (years) | 0.04 (0.12)<br>$p = 0.721$ | 0.04 (0.12)<br>$p = 0.740$ | 0.04 (0.12)<br>$p = 0.755$ | — |
| Time × Age at onset | 0.56 (0.19)*<br>$p = 0.004$ | 0.34 (0.12)*<br>$p = 0.004$ | 0.33 (0.10)*<br>$p = 0.002$ | — |
| Time × Statin exposure | –0.43 (0.65)<br>$p = 0.508$ | –0.09 (0.39)<br>$p = 0.821$ | –0.32 (0.34)<br>$p = 0.348$ | — |
| Time (0–2 y) × Age at onset | — | — | — | 0.93 (0.21)**<br>$p < 0.001$ |
| Time (> 2 y) × Age at onset | — | — | — | 0.02 (0.10)<br>$p = 0.882$ |
| Time (0–2 y) × Statin exposure | — | — | — | –0.71 (0.66)<br>$p = 0.287$ |
| Time (> 2 y) × Statin exposure | — | — | — | –0.07 (0.32)<br>$p = 0.831$ |
| **Model Fit** | | | | |
| Observations | 1,395 | 1,787 | 1,933 | 1,933 |
| Patients | 214 | 214 | 214 | 214 |
| ICC | 0.61 | 0.62 | 0.61 | 0.61 |
| **Random Effects (SD)** | | | | |
| Random intercept SD | 6.46 | 6.46 | 6.48 | 6.29 |
| Random slope SD (time) | 1.89 | 1.09 | 0.92 | 0.69 |
| Residual SD | 5.15 | 5.06 | 5.16 | 5.05 |

MMT: manual muscle testing; ICC: intraclass correlation coefficient; SD, standard deviation.

Values are the regression coefficient ($\beta$) (standard error) and p-value. Model 1 is the fully adjusted model restricted to visits within 5 years of the baseline visit (identical to Model 5 in Table 2); Models 2 and 3 use the same specification with follow-up extended to 10 years and to all available follow-up, respectively. Model 4 uses all available follow-up and models time as a spline term with separate slopes for years 0–2 and >2 after the baseline visit; it includes age at onset, statin exposure, and their interactions with each time segment. Age at onset is centered at 50 years and expressed per decade; diagnostic delay is the time from symptom onset to the first visit, in years.

* $p < 0.05$; ** $p < 0.001$.

**Supplemental Table 5.** Beta mixed-effects models of MMT trajectory over the first five years of follow-up

| Parameter | Model 0<br>Intercept only | Model 1<br>Time only | Model 2<br>Statin exposure | Model 3<br>Age of onset | Model 4<br>Both predictors | Model 5<br>Fully adjusted |
|---|---|---|---|---|---|---|
| **Fixed Effects** | | | | | | |
| Intercept | 1.72 (0.08)**<br>$p < 0.001$ | 1.62 (0.08)**<br>$p < 0.001$ | 1.28 (0.15)**<br>$p < 0.001$ | 1.56 (0.08)**<br>$p < 0.001$ | 1.35 (0.18)**<br>$p < 0.001$ | 1.35 (0.20)**<br>$p < 0.001$ |
| Time from baseline (years) | — | 0.15 (0.03)**<br>$p < 0.001$ | 0.06 (0.07)<br>$p = 0.364$ | 0.11 (0.03)**<br>$p < 0.001$ | 0.17 (0.08)*<br>$p = 0.032$ | 0.17 (0.08)*<br>$p = 0.031$ |
| Age at onset (per decade, centered at 50) | — | — | — | 0.12 (0.05)*<br>$p = 0.022$ | 0.06 (0.07)<br>$p = 0.434$ | 0.05 (0.08)<br>$p = 0.535$ |
| Statin exposure (yes vs. no) | — | — | 0.44 (0.17)*<br>$p = 0.011$ | — | 0.32 (0.23)<br>$p = 0.170$ | 0.29 (0.24)<br>$p = 0.219$ |
| Race — Black vs. White | — | — | — | — | — | −0.07 (0.19)<br>$p = 0.707$ |
| Race — Other vs. White | — | — | — | — | — | −0.21 (0.25)<br>$p = 0.405$ |
| Biological sex (male vs. female) | — | — | — | — | — | 0.10 (0.15)<br>$p = 0.505$ |
| Time from symptom onset to baseline visit (years) | — | — | — | — | — | 0.003 (0.018)<br>$p = 0.870$ |
| Time × Age at onset (per decade of age) | — | — | — | 0.07 (0.02)*<br>$p = 0.003$ | 0.08 (0.03)*<br>$p = 0.005$ | 0.08 (0.03)*<br>$p = 0.005$ |
| Time × Statin exposure | — | — | 0.11 (0.08)<br>$p = 0.183$ | — | −0.08 (0.10)<br>$p = 0.422$ | −0.08 (0.10)<br>$p = 0.420$ |
| **Model Fit** | | | | | | |
| Observations | 1,395 | 1,395 | 1,395 | 1,395 | 1,395 | 1,395 |
| Patients | 214 | 214 | 214 | 214 | 214 | 214 |
| ICC | 0.971 | | | | | |
| **Random Effects (SD)** | | | | | | |
| Random intercept SD | 0.97 | 0.92 | 0.89 | 0.90 | 0.89 | 0.89 |
| Random slope SD (time) | — | 0.28 | 0.28 | 0.27 | 0.27 | 0.27 |
| Dispersion parameter ($\phi$) | 5.28 | 6.58 | 6.57 | 6.57 | 6.57 | 6.57 |

MMT: manual muscle testing; ICC: intraclass correlation coefficient; SD, standard deviation.

Sensitivity analysis accounting for the bounded range and ceiling effect of the MMT total score. The score was rescaled to a proportion of the maximum (MMT2/40), constrained to the interval 0.005–0.995, and modeled with a beta distribution and logit link. Values are the regression coefficient ($\beta$) (standard error) on the logit scale and p value; positive coefficients indicate greater strength. Model specifications mirror those in Table 2; Age at onset is centered at 50 years and expressed per decade; $\varphi$ is the precision parameter of the beta distribution (higher values indicate less variability around the mean).

* $p < 0.05$; ** $p < 0.001$

**Supplemental Table 6**. Linear mixed-effects models of anti-HMGCR antibody titer trajectory over the first five years of follow-up

| Parameter | Model 0<br>Intercept only | Model 1<br>Time only | Model 2<br>Statin exposure | Model 3<br>Age at onset | Model 4<br>Biological sex | Model 5<br>Race | Model 6<br>Fully adjusted |
|---|---|---|---|---|---|---|---|
| **Fixed Effects** | | | | | | | |
| Intercept | 1.52 (0.06)**<br>$p < 0.001$ | 1.54 (0.06)**<br>$p < 0.001$ | 1.69 (0.12)**<br>$p < 0.001$ | 1.58 (0.06)**<br>$p < 0.001$ | 1.71 (0.08)**<br>$p < 0.001$ | 1.48 (0.07)**<br>$p < 0.001$ | 1.69 (0.15)**<br>$p < 0.001$ |
| Time from baseline (years) | — | −0.02 (0.02)<br>$p = 0.283$ | 0.01 (0.04)<br>$p = 0.897$ | −0.03 (0.02)<br>$p = 0.066$ | −0.04 (0.03)<br>$p = 0.104$ | −0.02 (0.02)<br>$p = 0.316$ | −0.03 (0.02)<br>$p = 0.066$ |
| Age at onset (per decade, centered at 50) | — | — | — | −0.10 (0.04)*<br>$p = 0.018$ | — | — | −0.04 (0.05)<br>$p = 0.408$ |
| Statin exposure (yes vs. no) | — | — | −0.20 (0.14)<br>$p = 0.161$ | — | — | — | −0.07 (0.18)<br>$p = 0.705$ |
| Biological sex (male vs. female) | — | — | — | — | −0.35 (0.12)*<br>$p = 0.003$ | — | −0.27 (0.12)*<br>$p = 0.022$ |
| Race — Black vs. White | — | — | — | — | — | 0.09 (0.16)<br>$p = 0.576$ | 0.03 (0.15)<br>$p = 0.842$ |
| Race — Other vs. White | — | — | — | — | — | 0.62 (0.21)*<br>$p = 0.005$ | 0.60 (0.20)*<br>$p = 0.004$ |
| Time × Age at onset (per decade of age) | — | — | — | 0.01 (0.01)<br>$p = 0.234$ | — | — | 0.01 (0.01)<br>$p = 0.267$ |
| Time × Statin exposure | — | — | −0.04 (0.04)<br>$p = 0.345$ | — | — | — | — |
| Time × Biological sex | — | — | — | — | 0.03 (0.04)<br>$p = 0.462$ | — | — |
| Time × Race — Black | — | — | — | — | — | 0.00 (0.05)<br>$p = 0.968$ | — |
| Time × Race — Other | — | — | — | — | — | 0.00 (0.07)<br>$p = 0.944$ | — |
| **Model Fit** | | | | | | | |
| Observations | 536 | 536 | 515 | 515 | 515 | 536 | 515 |
| Patients | 162 | 162 | 157 | 157 | 157 | 162 | 157 |
| ICC | 0.78 | 0.84 | 0.85 | 0.85 | 0.85 | 0.84 | 0.84 |
| **Random Effects (SD)** | | | | | | | |
| Random intercept SD | 0.67 | 0.68 | 0.69 | 0.68 | 0.67 | 0.67 | 0.66 |
| Random slope SD (time) | — | 0.13 | 0.12 | 0.12 | 0.12 | 0.14 | 0.12 |
| Residual SD | 0.36 | 0.29 | 0.29 | 0.29 | 0.29 | 0.29 | 0.29 |

ICC: intraclass correlation coefficient; SD, standard deviation.

Values are the regression coefficient ($\beta$) (standard error) and p-value. The outcome is the anti-HMGCR autoantibody titer (AU) measured by ELISA. Age at onset is centered at 50 years and expressed per decade. * $p < 0.05$; ** $p < 0.001$

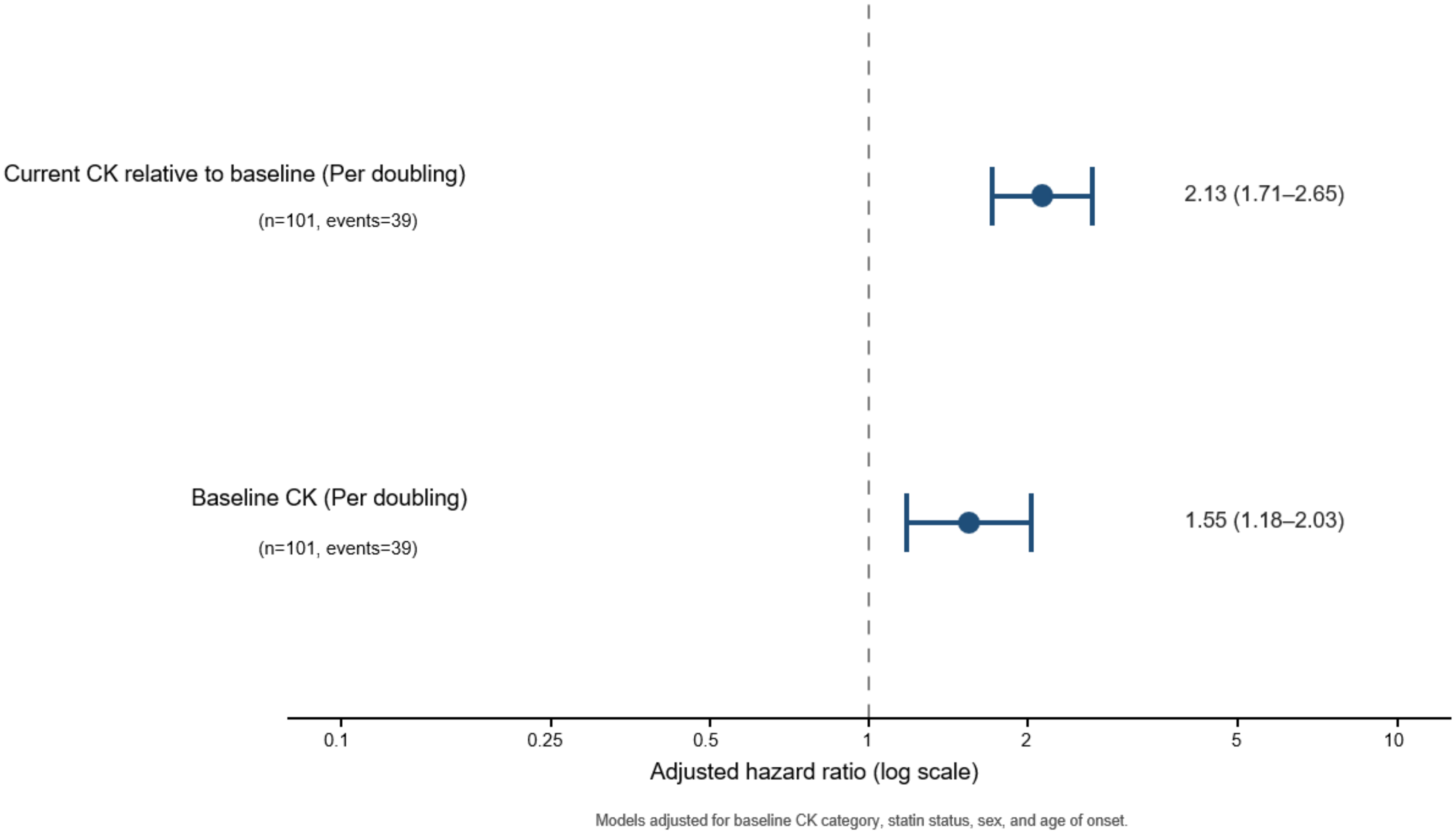


**Supplemental Figure 1. Cox proportional hazards model of relapse in patients with full strength in relation to most recent and baseline creatine kinase.** Doubling of the most recent CK relative to baseline (CK when reaching full strength) is associated with an increased risk of relapse, as is the baseline CK.

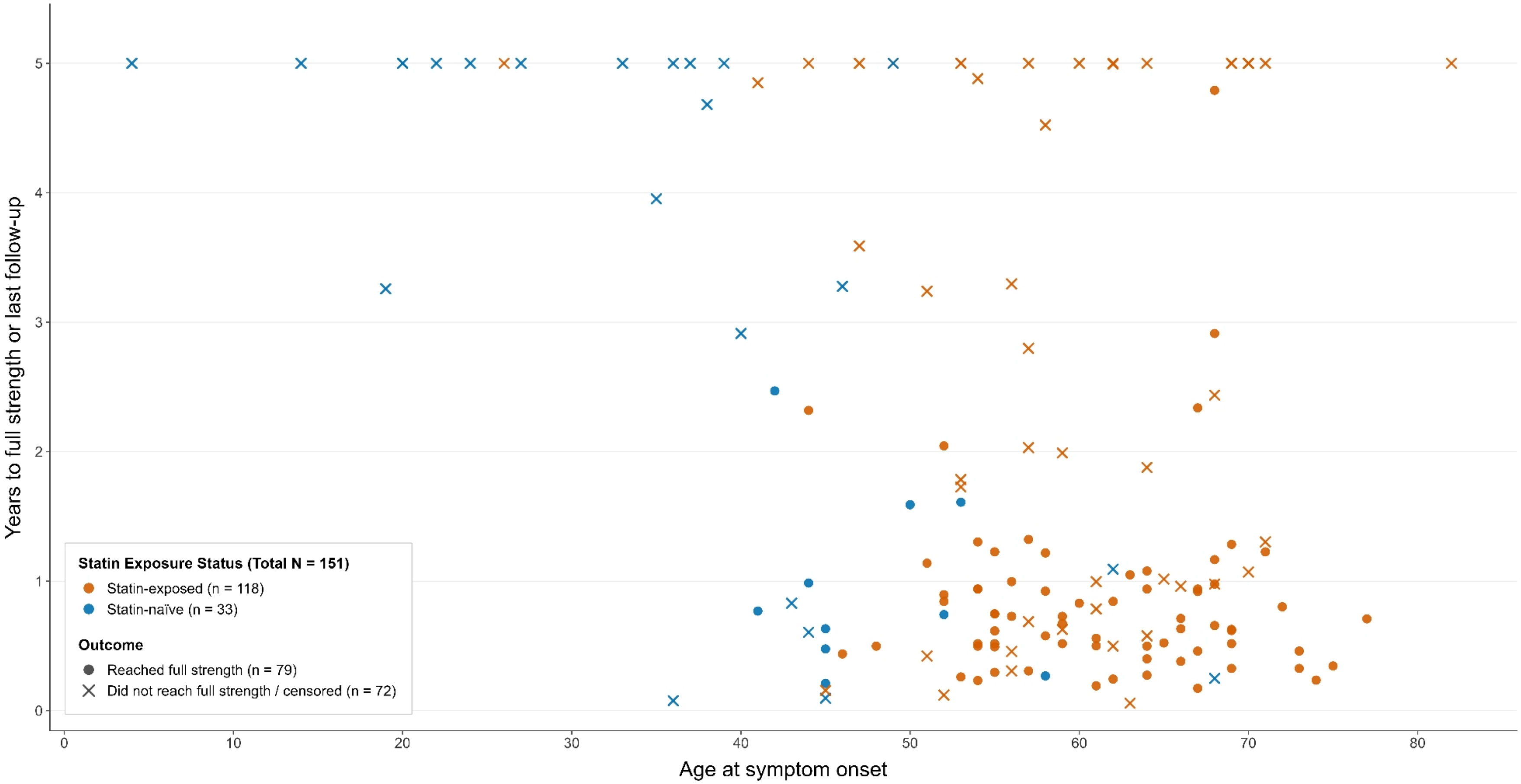


**Supplemental Figure 2. Scatterplot of time from the baseline visit to recovery of full strength according to age at symptom onset and statin exposure.** Each symbol represents one of the 151 patients with abnormal strength at baseline. Circles indicate patients who reached full strength, crosses indicate patients who did not reach full strength during follow-up. Censoring occurred at 5 years or the last follow-up visit.

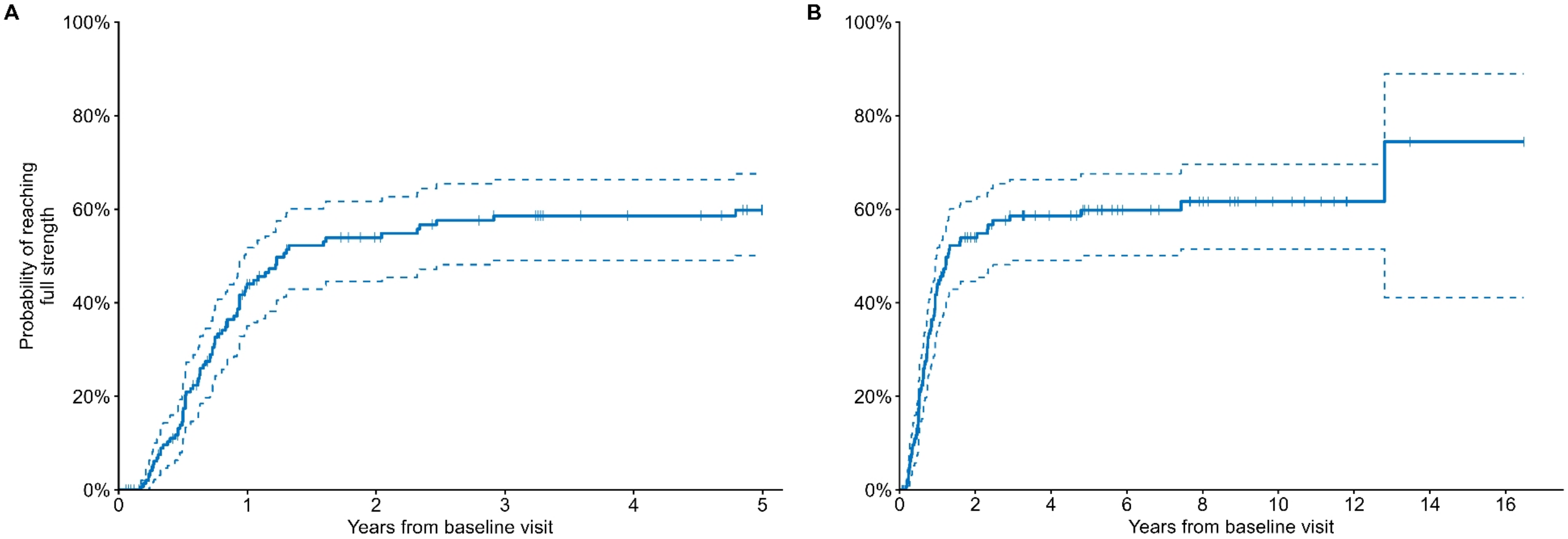


| | | | | | |
|---|---|---|---|---|---|
| **No. at risk** | | | | | |
| 151 | 71 | 51 | 42 | 36 | 30 |
| **Cumulative events** | | | | | |
| 0 | 61 | 73 | 78 | 78 | 79 |

| | | | | | | | | |
|---|---|---|---|---|---|---|---|---|
| **No. at risk** | | | | | | | | |
| 151 | 51 | 36 | 24 | 17 | 10 | 3 | 1 | 1 |
| **Cumulative events** | | | | | | | | |
| 0 | 73 | 78 | 79 | 80 | 80 | 80 | 81 | 81 |

**Supplemental Figure 3. Cumulative incidence of recovering full strength among all patients with weakness at baseline**. Kaplan–Meier estimates of the cumulative probability of reaching full strength. A. Follow-up truncated at 5 years. B. All available follow-up.

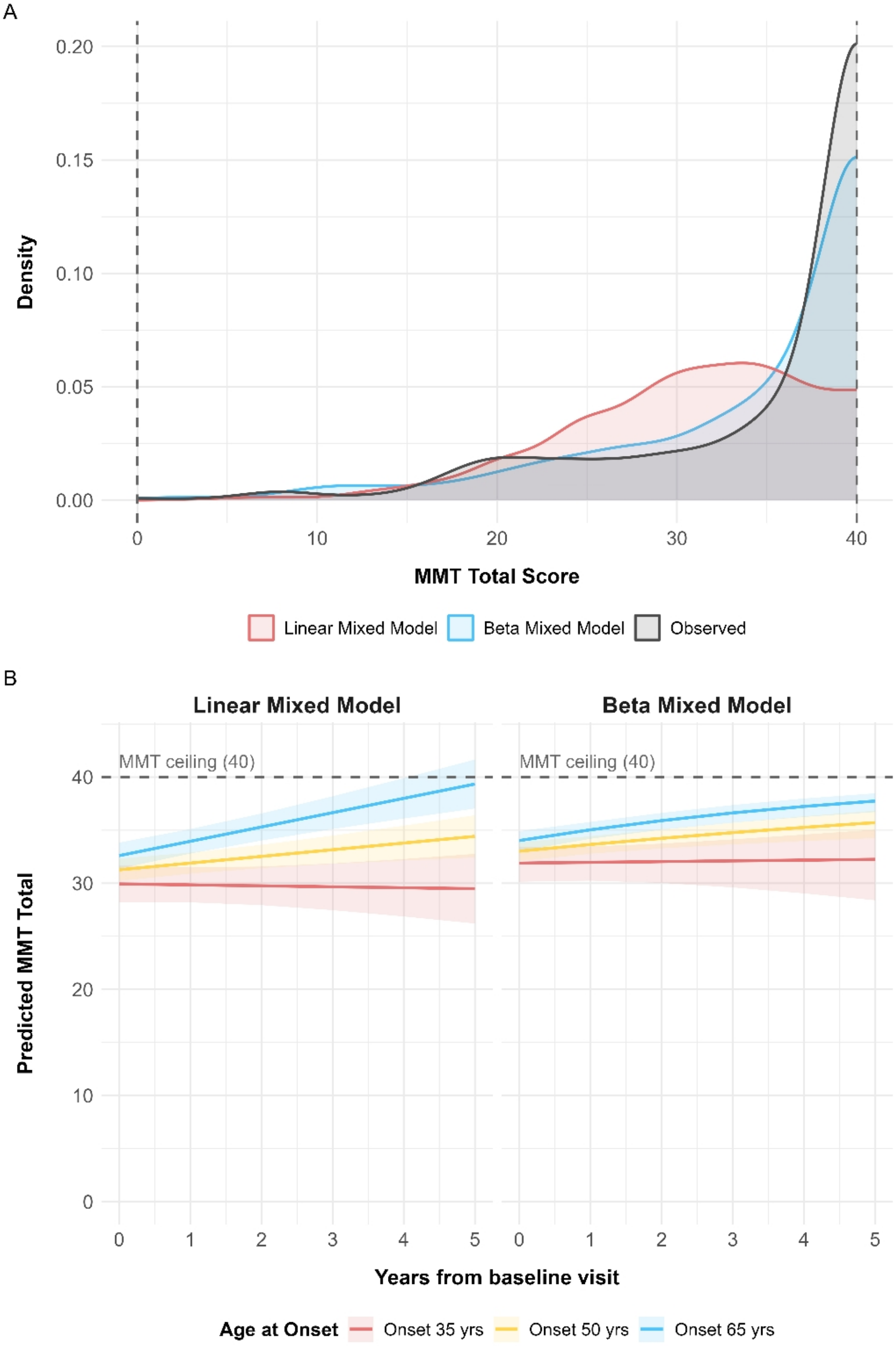


**Supplemental Figure 4. Comparison of linear mixed-effects model and beta mixed-effects model of MMT trajectories within 5 years from the baseline visit. A**. Density plot of observed MMT scores (gray; 1,395 visits in 214 patients) compared with simulated MMT observations from the linear mixed-effects model (red) and one from the beta mixed-effects model (blue), each including age at onset, statin exposure, and their interactions with time (Model 4 in Table 4 and Supplemental Table 5). Dashed vertical lines mark the limits of the MMT scale (0 and 40). **B**. Predicted mean MMT total score (lines) and 95% confidence intervals (shaded areas) over 5 years for exemplary patients with symptom onset at 35, 50, and 65 years of age, from the linear (left) and beta (right) mixed-effects models including age at onset and its interaction with time (Model 3 in Table 2 and Supplemental Table 5). Beta-model predictions were back-transformed to the 0–40 scale.
